# BEYOND STATISTICAL VALIDITY: EVALUATING THE CLINICAL PLAUSIBILITY OF SYNTHETIC HEALTHCARE DATA USING CLINICAL ESSENTIAL RELATIONSHIPS AND CLINICAL CHIMERA RULES

**DOI:** 10.64898/2026.12.09.26369775

**Authors:** Isidoro Calvo Lorenzo, Leire Roldán Ruiz, Álvaro Martínez Abad, Ibone Bustillo Zabalbeitia, María Montes Díaz, Susana García Gutiérrez, Inmaculada Arostegui Madariaga

**Affiliations:** Department of Orthopedic Surgery and Traumatology, Galdakao-Usansolo University Hospital, Galdakao, Vizcaya, Spain; Research Unit, Galdakao-Usansolo University Hospital, Galdakao, Vizcaya, Spain; Department of Mathematics, Faculty of Science and Technology, University of the Basque Country (UPV/EHU), Leioa, Vizcaya, Spain

**Keywords:** Synthetic data, Hip fractures, Generative adversarial networks, Clinical plausibility, Reproducibility of results

## Abstract

**Objective:** To develop and apply a clinical plausibility framework complementary to statistical fidelity metrics, using a hip fracture cohort to compare three synthetic data generators.

**Materials and Methods:** Data from 1,066 patients with hip fracture were used to generate ten replicates with each generator: Gaussian Copula, Conditional Tabular GAN (CTGAN), and CopulaGAN. Statistical evaluation included univariate and bivariate fidelity metrics and principal component analysis (PCA). Clinical plausibility was assessed using Clinical Essential Relationships (CER), evaluating established clinical associations; Soft Clinical Chimera Rules (SCCR), identifying unexpected but plausible combinations; and Hard Clinical Chimera Rules (HCCR), identifying combinations incompatible with clinical practice.

**Results:** Gaussian Copula reproduced univariate distributions and bivariate associations more closely than CTGAN and CopulaGAN. CER analysis revealed substantial weakening of clinical associations across all generators, particularly CTGAN and CopulaGAN. SCCR prevalence increased across synthetic datasets compared with the real cohort (19.9%). HCCR prevalence reached 16.8% with Gaussian Copula and 62.7% and 64.3% with CTGAN and CopulaGAN, respectively. These clinically incompatible combinations were absent from the real cohort.

**Discussion:** Statistical fidelity metrics did not reliably detect clinically implausible combinations, even when overall statistical similarity was high. Statistical fidelity alone is insufficient to establish clinical plausibility, and even the best-performing generator produced clinically implausible combinations.

**Conclusion:** The CER-SCCR-HCCR framework provides a reproducible, complementary approach to evaluating clinical relationships and implausible combinations in synthetic health data.

## BACKGROUND AND SIGNIFICANCE

The increasing digitization of healthcare has made clinical data a cornerstone of biomedical research and the development of machine learning (ML) tools. However, the use of clinical data for ML presents several challenges. First, the quality of data recorded in electronic health records (EHRs) may not meet the requirements of downstream analytical methods, creating a classic “garbage in, garbage out” (GIGO) problem ^1^. Despite advances in natural language processing (NLP) applied to EHRs, substantial amounts of patient information continue to be documented in unstructured form by healthcare professionals ^2^. This hinders the systematic extraction of structured clinical information and limits its reuse for secondary purposes. Second, data availability may be limited in specific clinical conditions or populations, particularly in rare diseases. Such limitations can restrict the training and generalizability of data-intensive ML models. Finally, ethical and legal considerations surrounding the use of patient clinical data for ML development remain important, despite regulations governing their appropriate use ^3^.

Synthetic data can be defined as “data that has been generated using a purpose-built mathematical model or algorithm, with the aim of solving a (set of) data science task(s)” ^4^. In principle, synthetic data can help address several of these challenges. Synthetic datasets can increase the effective volume of data when real-world observations are limited. In addition, the use of synthetic rather than directly identifiable clinical data for ML development may help mitigate some ethical and legal concerns, particularly those related to privacy and re-identification. However, synthetic data do not inherently correct limitations in the source data quality. Generative models may reproduce not only valid patterns but also errors, biases, and inconsistencies present in the original dataset. Consequently, the quality of synthetic data remains strongly dependent on the quality and characteristics of the real data from which it is generated ^5^.

The evaluation of synthetic data quality has traditionally focused on statistical fidelity, including similarity in univariate distributions and multivariate associations, together with an assessment of downstream utility, such as the ability of synthetic data to support ML model development ^6^. However, statistical fidelity does not necessarily imply preservation of clinically meaningful relationships. A synthetic dataset may reproduce the distributions and overall statistical structure of the original data while generating combinations of variables that are clinically implausible or incompatible with the clinical context. Evaluating whether synthetic records remain clinically plausible is therefore an important complementary component of synthetic healthcare data assessment.

Several approaches have been proposed to extend synthetic healthcare data evaluation beyond statistical fidelity, incorporating dimensions such as analytical utility, privacy, and clinical domain knowledge ^7^. Among these approaches, the TIMA (Team-Implementation Multidisciplinary Approach) framework emphasizes the integration of clinical expertise into both the generation and evaluation of synthetic data ^8^. Nevertheless, specific and reproducible procedures for assessing whether clinically meaningful relationships are preserved within synthetic datasets remain limited. This gap is particularly relevant because clinically important dependencies may be attenuated or distorted without producing substantial differences in conventional distributional metrics. In this context, we propose an evaluation strategy that combines statistical fidelity with a structured assessment of clinical plausibility using Clinical Essential Relationships (CER) and Soft and Hard Clinical Chimera Rules (SCCR and HCCR).

The objectives of this study were to (1) compare three tabular synthetic data generators using statistical fidelity metrics and (2) propose and apply a complementary framework for evaluating clinical plausibility based on CER, SCCR, and HCCR.

## METHODS

### Dataset

This study used a dataset collected at our institution to analyze, using ML techniques, the variables that influence readmission at 6 months among patients aged 75 years or older with a hip fracture without a concomitant fracture involving the same femur. We retrieved our cohort of patients recorded in the Spanish National Hip Fracture Registry (RNFC) ^9^ from May 2020 through October 2024 (n = 1,316 patients). Based on the tabular structure of this registry, the dataset was enriched with data from 9 different sources derived from structured databases at our institution (Appendix 1). To achieve this, an Extract, Transform, and Load (ETL) process was performed in a PostgreSQL database, from which the clinical dataset was obtained. First, duplicates were removed. Cases of patients who had died during hospitalization for the primary fracture were excluded from the dataset. Next, variables with more than 40% missing values were removed. Missing values for continuous variables were imputed using the k-nearest neighbors technique. Missing values for ordinal and categorical variables were imputed with a constant. This resulted in a dataset with 1,066 cases and 240 variables. Given the high number of variables relative to the cohort size, dimensionality reduction was considered necessary to limit model complexity and facilitate the assessment of relationships among variables. Because the dataset had originally been developed for an ML study of 6-month readmission, the variable selection obtained a priori using a LASSO model (penalization λ = 0.05) was retained for the present study. This selection was established independently of the synthetic data generation and was therefore not influenced by the performance of any of the generators evaluated here. The LASSO model selected 33 variables. Two additional clinically relevant variables—fracture type and type of surgery—were subsequently included because the objective of the present study was to evaluate synthetic data rather than develop a predictive model. Hematocrit was also added to permit assessment of its strong biological relationship with hemoglobin, which had been selected by LASSO. The 6-month readmission outcome was retained as the outcome variable. The final dataset therefore comprised 1,066 cases and 37 variables (Appendix 2).

### Synthetic Data Generation

In this study, we compared three synthetic data generators: Gaussian Copula ^10^, Conditional Tabular Generative Adversarial Network (CTGAN) ^11^, and CopulaGAN ^12^. Each generator was used to produce ten synthetic replicates, each containing 1,066 records, matching the size of the real dataset. The default configuration of the Synthetic Data Vault (SDV) library for Python was used, with the number of training epochs for CTGAN and CopulaGAN increased to 300.

For CTGAN and CopulaGAN, ten independent training replicates were performed using pseudorandom seeds from 1 to 10. For Gaussian Copula, a single model was fitted and ten synthetic datasets were generated by explicitly varying the random_state of the sampling process from 1 to 10. This distinction reflects the different mechanisms used by the SDV synthesizers to control randomness and ensured ten non-identical synthetic replicates for each generator. For Gaussian Copula, explicitly setting the sampling random_state was necessary because setting np.random.seed() alone does not guarantee different samples from the same fitted synthesizer, as described in the corresponding SDV GitHub issue (https://github.com/sdv-dev/SDV/issues/2177). This approach therefore allowed ten non-identical synthetic datasets to be generated from the same fitted Gaussian Copula model.

### Statistical Fidelity

In this work, statistical fidelity is defined as the degree to which synthetic data preserves the statistical properties and distributions of the real data. It was assessed at three complementary levels: univariate distributions, global dataset structure, and bivariate associations.

#### Univariate fidelity

For numerical variables (including the ordinal American Society of Anesthesiologists -ASA- score), the absolute difference between the synthetic and real mean and standard deviation (SD) was computed for each replicate and normalized by the range (maximum minus minimum) of the variable in the real dataset. For categorical variables, the mean absolute difference between real and synthetic category proportions was computed for each variable and averaged across variables. Results were summarized as the mean ± SD across the ten replicates for each synthesizer. Univariate and bivariate discrepancies were summarized as the mean absolute error (MAE), defined as the mean, across the ten replicates, of the absolute difference between each replicate and the real dataset for the corresponding statistic (mean, SD, category proportion or association coefficient).

#### Global structure

Principal component analysis (PCA) was used to visualize the overall structure of the real and synthetic datasets and to assess the extent to which the synthetic datasets reproduced the main patterns of variation observed in the real data. The dispersion of the first two principal components was additionally quantified using their SD with synthetic-to-real ratios calculated for both measures.

#### Bivariate fidelity

Relationships between pairs of variables were evaluated using association measures appropriate to their data types. Pearson’s correlation coefficient was used for continuous variables, the Phi coefficient for dichotomous variables, and Cramér’s V for categorical variables with more than two categories. Associations between continuous and dichotomous variables were assessed using the point-biserial correlation coefficient. To evaluate nonlinear dependencies, mutual information was also calculated. The fidelity for pairwise association measures was assessed following the same procedure used for univariate statistical measures.

### Clinical Essential Relationships and Clinical Chimera Rules

The clinical literature on hip fractures in elderly patients describes associations between certain variables that reflect well-established physiological, epidemiological, or clinical care relationships. These relationships should be preserved in both the original dataset and the synthetic datasets if the latter adequately reflect clinical reality. We refer to CERs as those fundamental clinical associations that serve as a benchmark for evaluating the clinical plausibility of synthetic data. In this study, these relationships were used as a key criterion for assessing whether synthetic datasets preserved clinically relevant knowledge.

Six CERs were selected. Five of them were based on clinical-epidemiological criteria: the relationship between 6-month readmission and ASA classification ^13^; the relationship between previous admissions and whether any of those admissions occurred at the referring hospital; the type of primary surgical procedure for hip fracture repair based on fracture type ^14^; sex and treatment with tamsulosin ^15^; and continuity of inhaled therapy following hospital discharge from the index episode. Two of these relationships—the relationship between previous admissions and admission to the referring hospital, and continuity of inhaled therapy after discharge—were derived from continuity-of-care patterns specific to our institutional practice rather than from externally validated clinical evidence. Additionally, the relationship between hemoglobin and hematocrit in the admission blood test was included as a CER based on physiological criteria ^16^.

From these six CERs, two sets of clinical plausibility rules were defined using the concept of clinical chimeras. Depending on the degree of incompatibility, they were classified as SCCR, which represent clinically unexpected but possible situations, and HCCR, which represent combinations considered incompatible with standard clinical practice.

First, three SCCRs were established. These were: (1) patients classified as ASA IV who did not experience 6-month readmission, given that the risk of readmission increases as ASA classification increases ^13^; (2) discontinuation of inhaled therapy for asthma or chronic obstructive pulmonary disease (COPD) following hospital discharge from the index episode; and (3) patients with prior hospital admissions, but none recorded at their referring hospital. The first rule is deliberately mild: it is a common combination that tests whether generators preserve weak probabilistic relationships. For each synthetic replicate, the percentage of records meeting at least one of these SCCRs was calculated and compared with that observed in the original dataset.

Second, four HCCRs were defined. These were: (1) hematocrit values outside the range of 2.5 to 3.5 times the hemoglobin concentration. The rule was based on the classic physiological relationship hematocrit (%) ≈ 3 × hemoglobin (g/dL), widening the acceptable range (2.5-3.5) to account for biological and analytical variability ^16^; (2) subcapital fractures treated with an intramedullary nail; (3) subtrochanteric fractures treated with cannulated screws ^14^; and (4) female patients treated with tamsulosin ^15^. For each synthetic replicate, the percentage of records meeting at least one of these HCCRs was calculated and compared with that observed in the original dataset. For each synthesizer, the results were expressed as the mean ± SD of the ten independent generations. The CERs, SCCRs, and HCCRs were defined by consensus among the clinical authors before the synthetic datasets were generated.

The overall analytical framework is summarized in Figure 1, integrating conventional assessments of statistical fidelity with a clinical plausibility framework based on CER, SCCR, and HCCR.

**Figure 1.**
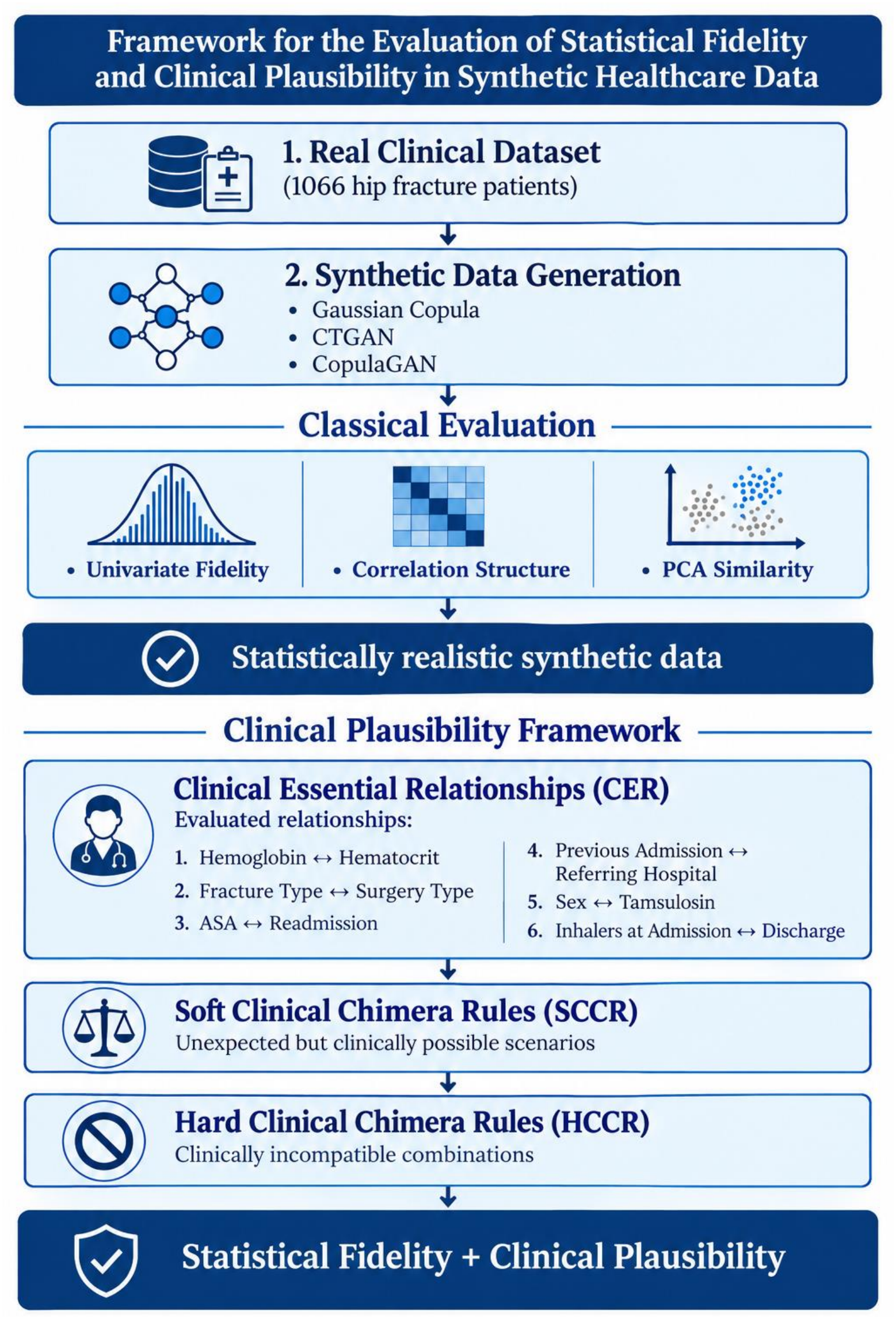
Framework for the evaluation of statistical fidelity and clinical plausibility in synthetic healthcare data.

### Software and Tools

Data processing, the generation of synthetic datasets, and statistical analyses were performed in Python (version 3.12.3). Synthetic data were generated using the Synthetic Data Vault (SDV, version 1.34.1) library. Pandas and NumPy were used for data analysis and processing, while correlation metrics and principal component analysis were performed using scikit-learn and SciPy. Graphical representation was carried out using Matplotlib.

## RESULTS

### Univariate distributions and PCA components

Gaussian Copula exhibited the smallest errors in reproducing the mean (MAE = 0.003 ± 0.001), the SD (0.007 ± 0.002), and the categorical distributions (0.007 ± 0.001) (Table 1). CTGAN and CopulaGAN showed higher errors and greater variability across generations. Variable-level errors are provided in Appendix 3.

**Table 1.**
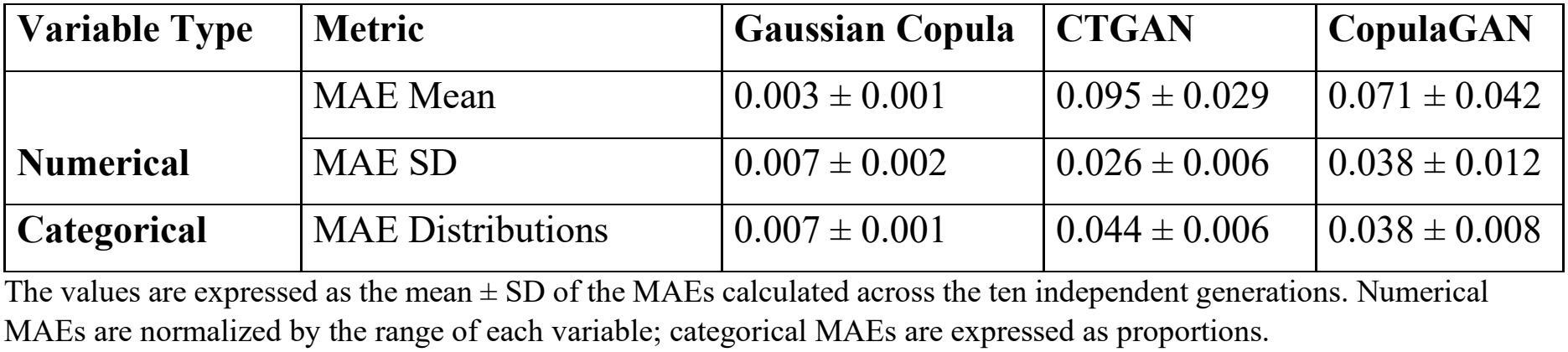
Univariate fidelity of the synthetic datasets relative to the real dataset.

Principal component analysis showed substantial overlap between the real and synthetic data distributions (Figure 2). The first two principal components explained 17.7% and 11.8% of the total variance, respectively. The standard deviation ratios for PC1 and PC2, relative to the real cohort, were 0.92 and 0.90 for Gaussian Copula, 0.87 and 0.95 for CTGAN, and 0.96 and 0.95 for CopulaGAN. These results indicate that all three generators broadly preserved the dispersion of the real data in the first two principal components, although the extent of dispersion differed across generators and components.

**Figure 2.**
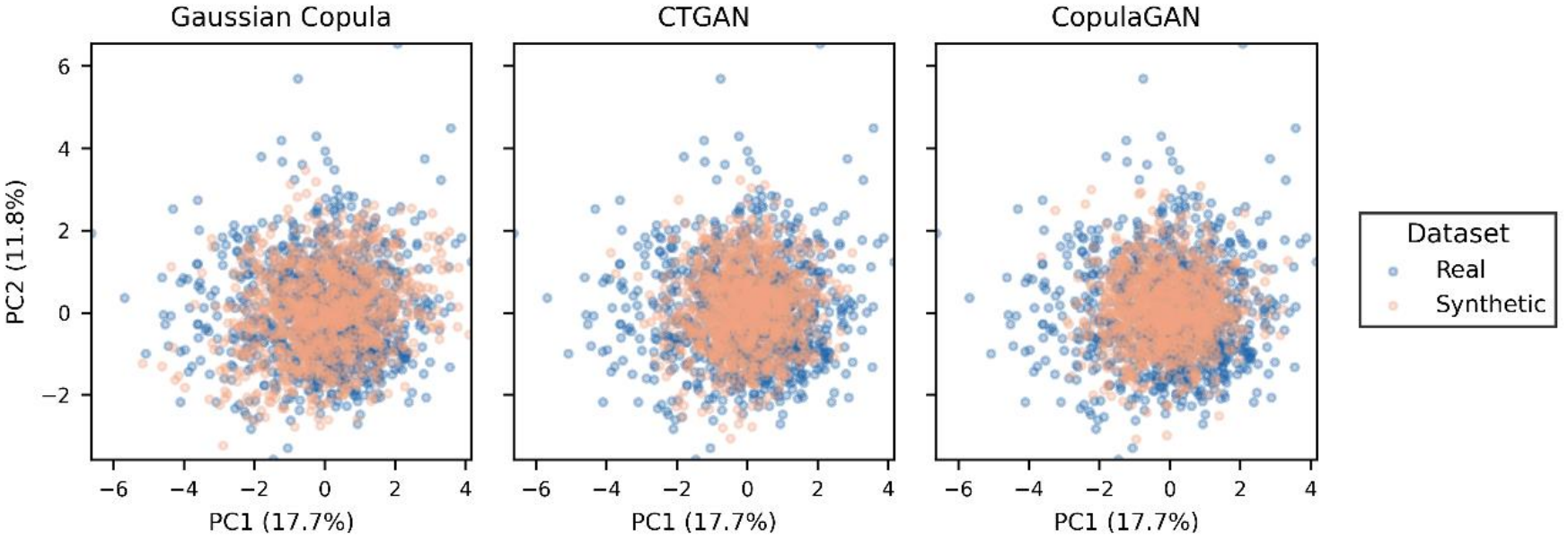
Principal component analysis (PCA) of the real dataset and the synthetic datasets generated using Gaussian Copula, CTGAN, and CopulaGAN in the first replicate of each model. The synthetic records were projected onto the principal components fitted to the real dataset. Each panel overlays the real records and the corresponding synthetic records. The percentages indicated on the axes represent the proportions of variance explained by the first two principal components in the real dataset.

### Bivariate Structure

The Gaussian Copula achieved the lowest MAE across all association metrics evaluated (Table 2). The greatest difference among generators was observed in Pearson correlations, with an MAE of 0.026 ± 0.006 for the Gaussian Copula, compared to 0.187 ± 0.012 for CTGAN and 0.192 ± 0.018 for CopulaGAN.

**Table 2.** Bivariate structure.

| **Association Type** | **Metric (MAE)** | **Gaussian Copula** | **CTGAN** | **CopulaGAN** |
|---|---|---|---|---|
| **Numerical-numerical** | Pearson | 0.026 ± 0.006 | 0.187 ± 0.012 | 0.192 ± 0.018 |
| **Binary-binary** | Φ (Phi) | 0.051 ± 0.001 | 0.059 ± 0.001 | 0.057 ± 0.001 |
| **Categorical-categorical** | Cramér’s V | 0.146 ± 0.007 | 0.197 ± 0.005 | 0.200 ± 0.004 |
| **Numerical-binary** | Point-biserial | 0.052 ± 0.002 | 0.075 ± 0.003 | 0.077 ± 0.003 |
| **Nonlinear dependencies** | Mutual Information | 0.008 ± < 0.001 | 0.009 ± < 0.001 | 0.009 ± < 0.001 |

Values are expressed as the mean ± SD of the ten independent replicates. For error metrics, the MAE relative to the actual dataset is shown.

The differences were smaller for binary associations (Phi: 0.051 ± 0.001, 0.059 ± 0.001, and 0.057 ± 0.001, respectively), categorical associations (Cramér’s V: 0.146 ± 0.007, 0.197 ± 0.005, and 0.200 ± 0.004) and numeric-binary associations (point-biserial: 0.052 ± 0.002, 0.075 ± 0.003, and 0.077 ± 0.003). Mutual information showed in absolute terms smaller differences between models, with an MAE of 0.008 ± < 0.001 for the Gaussian Copula and 0.009 ± < 0.001 for both GAN models.

### Clinical Essential Relationships

The Gaussian Copula preserved the association strength closest to that of the real data in five of the six CERs evaluated (Table 3). The hemoglobin-hematocrit relationship was virtually identical to that observed in the real data (r = 0.968), with r = 0.968 ± 0.003 for the Gaussian Copula, while it was almost completely lost in CTGAN (−0.007 ± 0.046) and CopulaGAN (0.018 ± 0.046).

**Table 3.** Preservation of Clinical Essential Relationships in the synthetic datasets.

| **Clinical Essential Relationships** | **Metric** | **Real** | **Gaussian** | **CTGAN** | **CopulaGAN** |
|---|---|---|---|---|---|
| **ASA - Readmission** | Spearman | 0.124 | -0.014 ± 0.039 | 0.002 ± 0.026 | 0.014 ± 0.025 |
| **Hb - Hematocrit** | Pearson | 0.968 | 0.968 ± 0.003 | -0.007 ± 0.046 | 0.018 ± 0.046 |
| **Fracture type - Surgery type** | Cramér's V | 0.643 | 0.241 ± 0.018 | 0.072 ± 0.007 | 0.074 ± 0.013 |
| **Previous admission - Reference hospital** | Phi | 0.950 | 0.291 ± 0.028 | -0.017 ± 0.016 | 0.016 ± 0.023 |
| **Sex - Tamsulosin** | Phi | 0.377 | 0.057 ± 0.025 | 0.006 ± 0.039 | 0.023 ± 0.025 |
| **Inhalers at admission - Discharge** | Phi | 0.481 | 0.065 ± 0.042 | 0.011 ± 0.029 | 0.039 ± 0.020 |

Values for the real dataset represent the association measure calculated in the original cohort. Synthetic dataset values are expressed as mean ± SD across ten independent replicates. These values represent association measures, not mean absolute errors (MAEs).

The association between fracture type and surgery (Cramér’s V = 0.643 in the real data) was reduced to 0.241 ± 0.018, 0.072 ± 0.007, and 0.074 ± 0.013 for the Gaussian Copula, CTGAN, and CopulaGAN, respectively. The relationship between ASA status and readmission also weakened compared to the actual value (Spearman = 0.124), with values of −0.014 ± 0.039, 0.002 ± 0.026, and 0.014 ± 0.025.

The remaining CERs showed a similar pattern. The association between prior admissions and referring hospital went from Φ = 0.950 in the real data to 0.291 ± 0.028 in the Gaussian Copula and values close to zero in CTGAN and CopulaGAN. The relationships between sex and tamsulosin, and between inhalers at admission and discharge, also showed a loss of strength, although the Gaussian Copula consistently maintained values closest to those observed. The distribution of CER values across the 10 synthetic replicates is shown in Appendix 4.

Overall, the Gaussian Copula preserved clinically essential relationships better than the GAN models, although most of its associations were also attenuated. CTGAN and CopulaGAN collapsed to values close to zero in all six CERs.

### Soft and Hard Clinical Chimera Rules

In the real dataset, 19.89% of patients had at least one SCCR (Table 4). This proportion increased in all three synthetic models: 35.61 ± 1.74% for Gaussian Copula, 40.66 ± 9.45% for CTGAN, and 38.58 ± 4.49% for CopulaGAN.

**Table 4.**
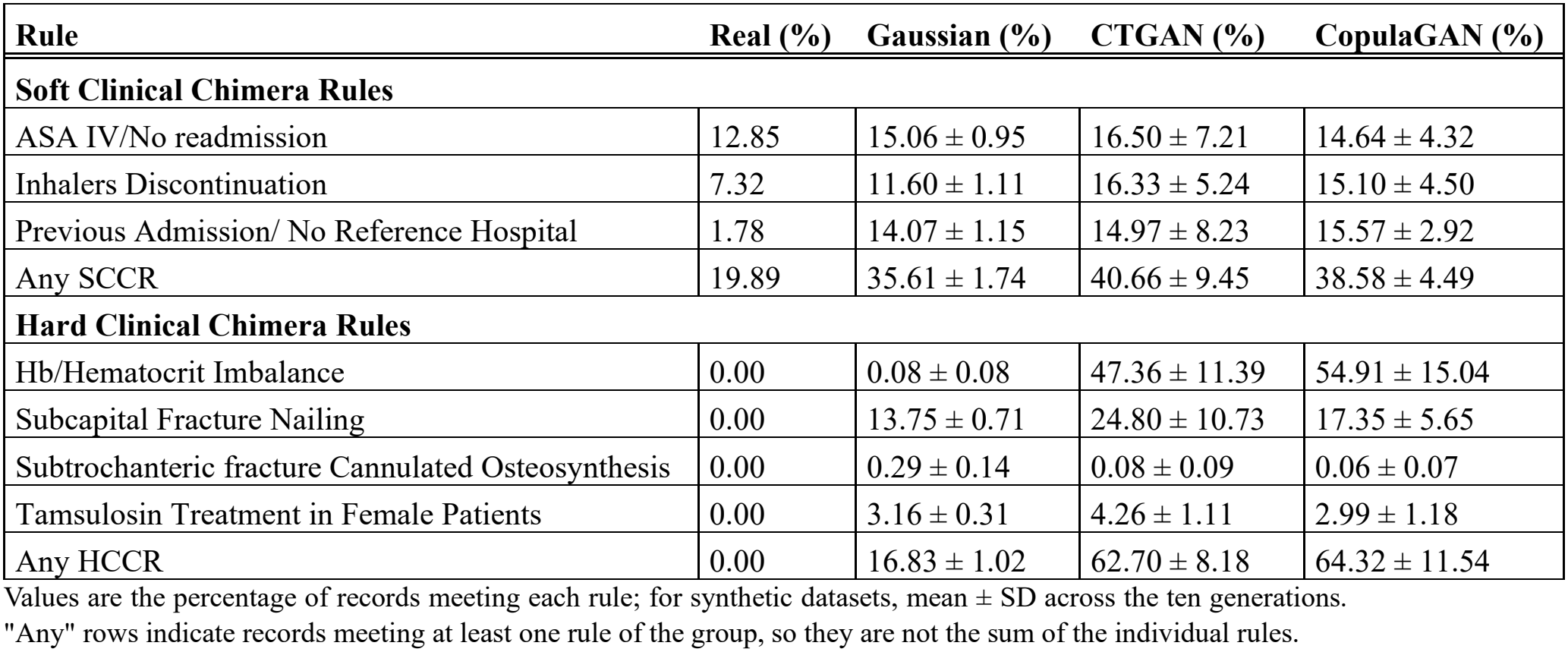
Frequency of Clinical Chimera Rules identified in the synthetic datasets.

The combination of ASA IV without readmission was the most frequent SCCR in the real data (12.85%), Gaussian Copula (15.06 ± 0.95%) and CTGAN (16.50 ± 7.21%). The other two rules also increased in frequency in the synthetic datasets, particularly the combination of prior admissions without admission to the referring hospital, which reached approximately 14–16% in all three models compared to 1.78% in the real-world data.

No HCCR was detected in the real dataset. In contrast, all synthetic generators produced records that met at least one HCCR, with prevalences of 16.83 ± 1.02% for Gaussian Copula, 62.70 ± 8.18% for CTGAN, and 64.32 ± 11.54% for CopulaGAN.

The main difference among the generators concerned the hemoglobin-hematocrit ratio. This HCCR affected 47.36 ± 11.39% of patients generated by CTGAN and 54.91 ± 15.04% by CopulaGAN, compared with only 0.08 ± 0.08% with Gaussian Copula.

The combination of a subcapital fracture and treatment with an intramedullary nail was also common, with prevalences of 13.75 ± 0.71%, 24.80 ± 10.73%, and 17.35 ± 5.65% for Gaussian Copula, CTGAN, and CopulaGAN, respectively. The remaining HCCRs had prevalences of less than 5% across all models.

## DISCUSSION

The main finding of this study is that the metrics traditionally used to evaluate synthetic data do not guarantee the preservation of clinically relevant relationships. Although the three modelling approaches reproduced the overall structure of the data with adequate fidelity, they exhibited problems in faithfully reproducing the correlations between variables.

The bivariate evaluation revealed particularly marked differences in the associations between numerical variables, where the MAE of Pearson correlations was 0.026 ± 0.006 for Gaussian Copula, compared to 0.187 ± 0.012 and 0.192 ± 0.018 for CTGAN and CopulaGAN, respectively. The differences were smaller for binary (Φ), categorical (Cramér’s V), and nonlinear dependencies evaluated using mutual information.

In Gaussian copula models, the dependency structure is determined by the correlation matrix of the latent normal variables ^17^, consistent with the preserved correlations between continuous variables observed in this study. Categorical associations, however, were more affected, perhaps because a Gaussian dependence structure fits discrete variables poorly.

On the other hand, the reduced ability of GAN models to reproduce correlations could be explained by the fact that these models optimize the reproduction of the joint distribution of the data without imposing explicit constraints on the preservation of specific bivariate associations ^18^. Goncalves et al. ^19^ described similar limitations in GAN-based models, noting difficulties in adequately capturing the interdependence between certain variables and reproducing the full diversity of the observed distribution space.

The limited preservation of correlations between variables is particularly relevant when assessing clinical plausibility. The evaluation using CERs identified a marked loss of several clinically relevant associations in the synthetic datasets. Although the Gaussian Copula model best preserved most of the evaluated relationships, even this generator showed considerable differences in associations such as fracture type–surgery type (Cramér’s V: 0.241 ± 0.018 vs. actual 0.643) or previous admissions–previous admission to the referring hospital (Φ: 0.291 ± 0.028 vs. actual 0.950). These discrepancies were even greater in CTGAN and CopulaGAN.

The loss of these relationships was accompanied by the appearance of examples incompatible with clinical practice. It is particularly noteworthy that 62.70% of the records generated by CTGAN and 64.32% of those generated by CopulaGAN exhibited at least one characteristic incompatible with the physiological or clinical reality of hip fractures. In Gaussian Copula, this proportion was considerably lower, although it still reached 16.83%.

Yale et al. ^20^ reported that MedGAN, a GAN–autoencoder architecture for synthesizing discrete patient records, closely reproduced the probability of each diagnosis yet overestimated the number of diagnoses per patient, introducing spurious comorbidities that undermine the realism and usefulness of the data. The original MedGAN study also reported records with inconsistent combinations of male- and female-specific diagnoses, which physician reviewers detected ^21^. These observations are conceptually consistent with the clinical chimera rules identified in the present study.

Our results are consistent with recent developments in synthetic data evaluation frameworks, which propose moving beyond an assessment based exclusively on statistical fidelity metrics. Kurakova and Homayouni ^7^ propose a comprehensive framework that incorporates additional dimensions such as analytical utility, privacy, and domain-specific constraints, while the TIMA approach ^8^ emphasizes the need to incorporate expert knowledge into the clinical validation of synthetic data. In this context, the Clinical Essential Relationships and Clinical Chimera Rules proposed in this study constitute a complementary approach for reproducibly evaluating the preservation of relevant pathophysiological and clinical care relationships.

Overall, these results indicate that global fidelity metrics may be insufficient for evaluating the clinical plausibility of synthetic tabular healthcare data. Incorporating clinical expertise through explicit clinical relationships and rules allows the identification of clinically implausible relationships and combinations that may remain undetected by conventional statistical metrics.

### Limitations

Given the relationship between the sample size (1,066 patients) and the large number of variables initially available (240), dimensionality reduction was considered advisable before training the synthetic data generators. Variable selection was performed using LASSO, complemented by additional clinically relevant variables. This preprocessing limits evaluation to the selected variables; relationships involving excluded variables may therefore remain undetected. Data imputation could also introduce unreal values. Future studies with larger and more complete cohorts should evaluate synthetic data generation using a broader set of variables.

The generators were trained using the predefined SDV configuration, without additional hyperparameter optimization. Although this enhances reproducibility, specific optimization might have improved performance, particularly for the GAN models.

The ten independent replicates per generator also allowed us to assess the stability of the results across random initializations. Gaussian Copula showed low variability across replicates in the univariate fidelity metrics and in the chimera rules, whereas CTGAN and CopulaGAN showed appreciable variability, particularly in the SCCR and HCCR prevalences. This suggests that stability across initializations is itself a relevant property of synthetic data generators that should be assessed alongside conventional fidelity metrics.

CERs and clinical plausibility rules were selected by consensus among the researchers based on scientific evidence and standard clinical practice. Although efforts were made to maximize objectivity, their identification involves expert judgment and may vary among research groups. Thus, the absence of HCCRs in the original dataset should be interpreted within the specific context in which the rules were defined. For example, tamsulosin may be used in female patients, although this is not standard practice at our institution ^22^. Similarly, intramedullary nails may be indicated for subcapital fractures in certain circumstances, such as young patients ^23^ or associated femoral shaft fractures ^24^, which were not represented in our cohort. Thus, some rules considered “hard” in this study might function as “soft” rules in other clinical contexts.

Although many statistical metrics are applicable to any tabular dataset, the CERs and HCCRs defined here were specific to elderly patients with hip fractures. Their applicability should be evaluated in other medical specialties.

## CONCLUSION

The results of this study suggest that the statistical fidelity metrics commonly used to evaluate synthetic tabular healthcare data are necessary but not sufficient to assess their clinical plausibility. Clinical Essential Relationships and Clinical Chimera Rules provide complementary evaluation tools that can identify clinically relevant alterations and clinically implausible combinations that may remain undetected by conventional statistical metrics. In this cohort, the Gaussian Copula generally preserved clinical relationships better than the GAN-based approaches, although the findings do not imply that statistical fidelity alone ensures clinical plausibility. This framework may support the development of validation strategies for synthetic healthcare data that incorporate clinical knowledge and are more closely aligned with clinical practice.

## Data Availability

Patient-level data from the real cohort cannot be shared publicly because of privacy and ethical restrictions. Aggregated results supporting the findings are provided in the article and supplementary material. The code and a synthetic test dataset (first Gaussian Copula replicate) are available at https://github.com/isidoro-calvo-lorenzo/synthetic-clinical-plausibility. Additional data may be provided by the corresponding author upon reasonable request, subject to approval by the Research Ethics Committee and the institution responsible for the data.

## Code Availability

The code used to generate the synthetic data, perform statistical analysis, and evaluate clinical plausibility using CER, SCCR and HCCR is available in a public GitHub repository: https://github.com/isidoro-calvo-lorenzo/synthetic-clinical-plausibility. In addition, a synthetic test dataset (dataset_test.csv) is included, corresponding to the first replicate generated using the Gaussian Copula, which allows users to verify the functionality of the scripts without using real clinical data.

## Ethical Approval

The study was approved by the Research Ethics Committee of Galdakao-Usansolo University Hospital (protocol number 27/26). The committee exempted the study from the requirement for informed consent, owing to its retrospective nature and the infeasibility of contacting the cohort. The study was conducted in accordance with the principles of the Declaration of Helsinki and current regulations governing biomedical research and data protection.

## Authors’ contributions

I.C.L. conceived and designed the study, developed the methodology, generated the synthetic datasets, performed the statistical analyses, interpreted the results, prepared the figures and tables, and drafted the original manuscript.

S.G.G. and I.A.M. contributed to the study design, provided methodological guidance, critically reviewed the manuscript for important intellectual content, and supervised the study.

L.R.R., A.M.A., I.B.Z., and M.M.D. contributed to the collection and management of clinical data, critically reviewed the manuscript, and provided ideas.

All authors have read and approved the final manuscript and agree to be accountable for all aspects of the work.

## Acknowledgments

The authors would like to thank Dr. José López Vicario, Professor and Deputy Director of Strategic Projects at the School of Engineering of the Universitat Autònoma de Barcelona, and a member of the Wireless Information Networking (WIN) group, for promoting the idea of furthering the study of synthetic data using the clinical cohort employed in this work. His comments and guidance were essential to the initial conception of this research.

## Use of AI-assisted tools

ChatGPT (OpenAI), Claude (Anthropic), and Microsoft Copilot (Microsoft) were used to assist with Python code debugging and refinement, and with linguistic review of the manuscript. Claude was additionally used to check the manuscript for internal consistency, including cross-checking tables against appendices, and to draft wording for table notes and methodological descriptions. DeepL was used for English-language editing. The authors critically reviewed the outputs of these tools and retain full responsibility for the study design, methodological decisions, data analysis, interpretation of results, and final manuscript.

## APPENDICES

### APPENDIX 1: Data Sources for the SQL Database

| **Table** | **Content** |
|---|---|
| **RN_CORE** | Clinical and demographic data on hip fracture episodes from the RNFC |
| **RN_INE_2025** | Survival status 6 months after the fracture |
| **RN_ANAL_PRE_AGG** | Laboratory tests performed in the Emergency Department |
| **RN_ANAL_POST_AGG** | Postoperative laboratory tests |
| **RN_ATC_PRE_AGG** | Pharmacological treatment prior to admission |
| **RN_ATC_AGG** | Pharmacological treatment during hospitalization |
| **RN_ATC_POST_AGG** | Pharmacological treatment at discharge |
| **RN_TRANSFUSION_AGG** | Transfusions administered during hospitalization |
| **RN_REINGRESOS_PRE_AGG** | Hospital admissions during the 6 months prior to the fracture |
| **RN_REINGRESOS_AGG** | Hospital readmissions during the 6 months following the fracture |

### APPENDIX 2. Final study variables and definitions

| **1. Patient characteristics and clinical status** |  |
| **Variable** | **Description** |
|---|---|
| **Sex** | Patient sex as recorded in the clinical database. |
| **ASA score** | American Society of Anesthesiologists Physical Status Classification, reflecting the patient's preoperative physical status. |
| **Type of fracture** | Classification of the index hip fracture. |
| **2. Laboratory measurements and hospital course** |  |
| **Variable** | **Description** |
| **Preoperative hemoglobin (g/dL)** | Hemoglobin concentration measured during the index admission. |
| **Preoperative hematocrit (%)** | Hematocrit value recorded during the index admission. |
| **Preoperative red blood cell distribution width (RDW)** | RDW recorded during the index admission. |
| **Pressure ulcers** | Presence of pressure ulcers during the index hospital episode. |
| **Early ambulation** | Whether the patient achieved early postoperative mobilization, according to the study definition. |
| **Type of surgery** | Surgical procedure performed to treat the index hip fracture. |
| **Length of hospital stay** | Duration of the index hospital admission, expressed in days. |
| **Discharge destination** | Location or care setting to which the patient was discharged after the index admission. |
| **3. Medication-related variables** |  |
| **Variable** | **Description** |
| **Tramadol/acetaminophen prior to admission** | Recorded use of the tramadol/acetaminophen combination before the index admission. |
| **Oral anticoagulants prior to admission** | Recorded use of oral anticoagulants before the index admission. |
| **Insulin prior to admission** | Recorded use of insulin before the index admission. |
| **Acenocoumarol (Sintrom®) prior to admission** | Recorded use of acenocoumarol before the index admission. |
| **Prednisone prior to admission** | Recorded use of prednisone before the index admission. |
| **Loop diuretics during hospitalization** | Use or administration of loop diuretics during the index hospital admission. |
| **Vitamin D during hospitalization** | Use or administration of vitamin D during the index hospital admission. |
| **Acetylsalicylic acid during hospitalization** | Use or administration of acetylsalicylic acid during the index hospital admission. |
| **Inhalers for asthma/COPD at admission** | Use or administration of inhaled medication for asthma or chronic obstructive pulmonary disease (COPD) during the index hospital admission. |
| **Lipid-lowering medications during hospitalization** | Use or administration of lipid-lowering medication during the index hospital admission. |
| **Laxatives during hospitalization** | Use or administration of laxatives during the index hospital admission. |
| **Dietary supplements during hospitalization** | Use or administration of dietary supplements during the index hospital admission. |
| **Lorazepam after discharge** | Prescription or recorded use of lorazepam at discharge. |
| **Low-molecular-weight heparin after discharge** | Prescription or recorded use of low-molecular-weight heparin at discharge. |
| **Tramadol after discharge** | Prescription or recorded use of tramadol at discharge. |
| **Inhalers for asthma/COPD after discharge** | Prescription or recorded use of inhaled medication for asthma or COPD at discharge. |
| **Benzodiazepines after discharge** | Prescription or recorded use of benzodiazepines at discharge. |
| **Tamsulosin after discharge** | Prescription or recorded use of tamsulosin at discharge. |
| **Folic acid after discharge** | Prescription or recorded use of folic acid at discharge. |
| **Levothyroxine after discharge** | Prescription or recorded use of levothyroxine at discharge. |
| **Enalapril after discharge** | Prescription or recorded use of enalapril at discharge. |
| **Prednisone after discharge** | Prescription or recorded use of prednisone at discharge. |
| **Total number of medications** | Total number of medications recorded for the patient, according to the study's operational definition. |
| **4. Previous healthcare utilization** |  |
| **Variable** | **Description** |
| **Previous hospitalizations prior to the primary fracture** | Number of previous hospital admissions before the index hip fracture, according to the study's operational definition. |
| **Previous hospitalization at Galdakao-Usansolo Hospital** | Whether the patient had a previous hospital admission at Galdakao-Usansolo Hospital before the index hip fracture. |
| **5. Study outcome** |  |
| **Variable** | **Description** |
| **Readmission within six months after the hip fracture** | Whether the patient experienced a hospital readmission within six months after the index hip fracture, according to the study's outcome definition. |

### APPENDIX 3. Variable-level statistical fidelity

| **Numerical variables (MAE of mean / SD, original units)** |  |  |  |
| **Variable** | **Gaussian Copula** | **CTGAN** | **CopulaGAN** |
|---|---|---|---|
| ASA score | 0.02 / 0.01 | 0.06 / 0.10 | 0.04 / 0.08 |
| Length of hospital stay (days) | 0.08 / 0.39 | 2.89 / 0.58 | 2.69 / 1.44 |
| Preoperative RDW (%) | 0.03 / 0.24 | 0.96 / 0.27 | 0.91 / 0.72 |
| Preoperative hemoglobin (g/dL) | 0.03 / 0.03 | 1.29 / 0.28 | 0.91 / 0.37 |
| Preoperative hematocrit (%) | 0.09 / 0.09 | 4.15 / 0.90 | 2.81 / 1.10 |
| Total number of medications | 0.12 / 0.12 | 6.58 / 1.57 | 3.96 / 1.59 |
| **Categorical variables (MAE of category proportions, percentage points)** |  |  |  |
| **Variable** | **Gaussian Copula** | **CTGAN** | **CopulaGAN** |
| Sex | 1.00 | 8.06 | 13.10 |
| Previous hospitalization at Galdakao-Usansolo Hospital | 0.64 | 10.95 | 7.15 |
| Pressure ulcers | 0.89 | 2.44 | 3.31 |
| Early ambulation | 1.02 | 6.97 | 6.01 |
| Discharge destination | 0.56 | 8.34 | 6.07 |
| Type of fracture | 0.98 | 6.98 | 5.03 |
| Type of surgery | 0.53 | 3.73 | 3.12 |
| Low-molecular-weight heparin after discharge | 0.62 | 11.84 | 11.48 |
| Lorazepam after discharge | 0.84 | 5.52 | 4.82 |
| Loop diuretics during hospitalization | 1.47 | 9.77 | 7.54 |
| Tramadol after discharge | 0.35 | 0.29 | 0.63 |
| Acetylsalicylic acid during hospitalization | 0.97 | 7.39 | 4.47 |
| Vitamin D during hospitalization | 0.27 | 1.14 | 0.54 |
| Inhalers for asthma/COPD at admission | 1.14 | 6.64 | 5.23 |
| Inhalers for asthma/COPD after discharge | 1.50 | 1.96 | 2.43 |
| Benzodiazepines after discharge | 0.67 | 1.42 | 2.73 |
| Tramadol/acetaminophen prior to admission | 0.41 | 2.90 | 2.18 |
| Oral anticoagulants prior to admission | 0.60 | 2.91 | 0.98 |
| Lipid-lowering medications during hospitalization | 0.86 | 1.41 | 0.79 |
| Insulin prior to admission | 0.23 | 0.27 | 0.26 |
| Tamsulosin after discharge | 0.58 | 1.35 | 0.82 |
| Acenocoumarol prior to admission | 0.74 | 1.55 | 2.08 |
| Laxatives during hospitalization | 0.59 | 2.02 | 1.44 |
| Folic acid after discharge | 0.69 | 0.78 | 0.93 |
| Dietary supplements during hospitalization | 0.40 | 2.09 | 1.21 |
| Levothyroxine after discharge | 0.30 | 0.92 | 0.42 |
| Prednisone prior to admission | 0.28 | 1.10 | 1.60 |
| Prednisone after discharge | 0.93 | 2.11 | 2.13 |
| Enalapril after discharge | 0.24 | 0.90 | 0.79 |
| Readmission within 6 months | 1.32 | 12.52 | 12.48 |
| Previous hospitalizations prior to fracture (yes/no) | 1.33 | 9.00 | 5.00 |

Notes: Values are the MAE (mean, across the ten synthetic replicates, of the absolute error of each replicate relative to the real dataset), as defined in Methods (Statistical Fidelity). For numerical variables, errors in the mean and SD are shown in the original units of each variable (mean / SD); the ordinal ASA score was treated as numerical. For categorical variables, values are the MAE of the category proportions, in percentage points. "Previous hospitalizations prior to fracture (yes/no)" is a dichotomous variable derived from the number of previous hospitalizations prior to the primary fracture (Appendix 2) and was evaluated as categorical. Table 1 normalizes numerical errors by the range of each variable.

### APPENDIX 4: Clinical Essential Relationships across synthetic data replicates

**Figure A4.**
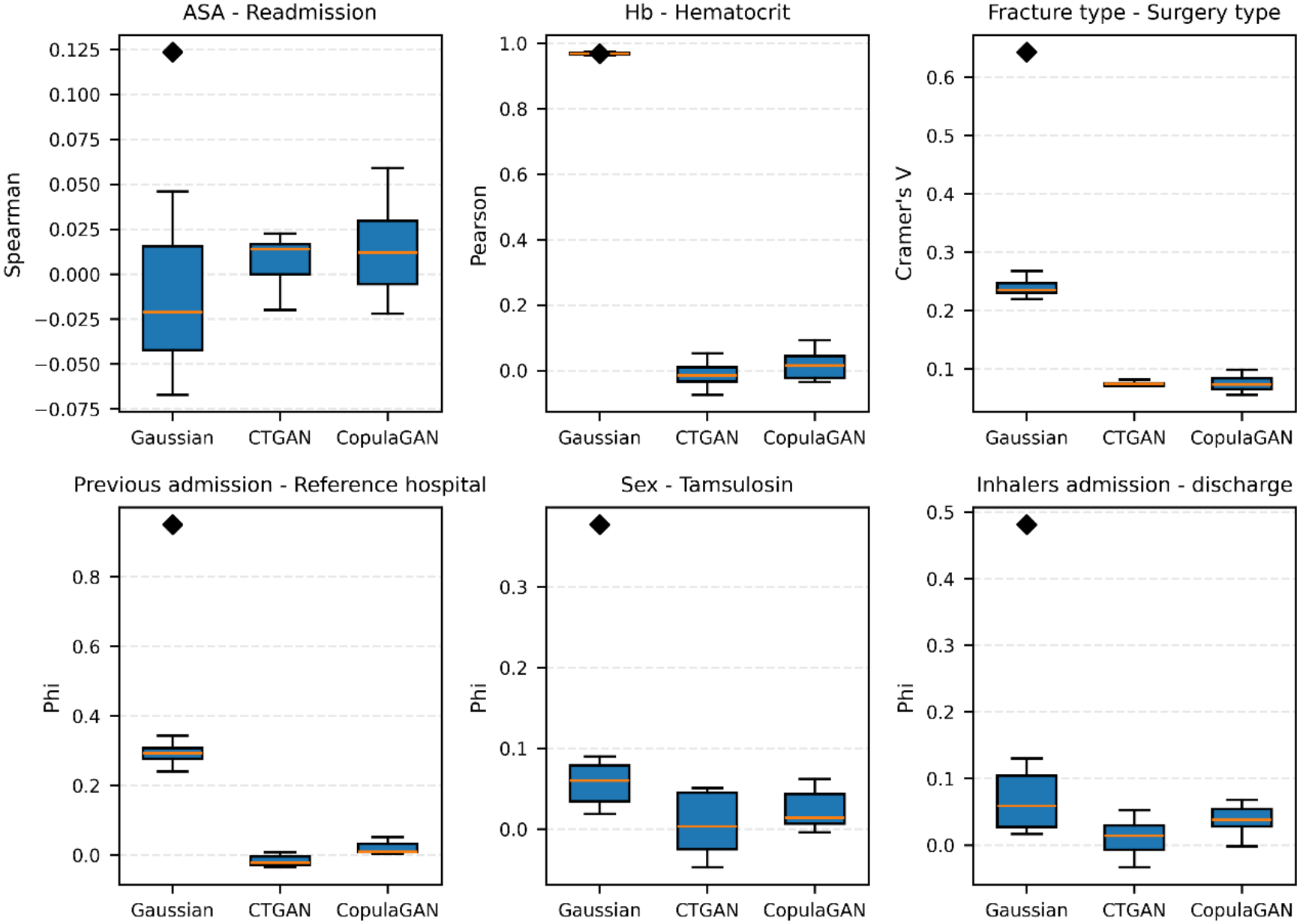
Boxplots show the distribution of association measures across the 10 synthetic replicates generated by each method. Black diamonds indicate the corresponding value observed in the real cohort. CERs included associations between ASA and readmission (Spearman’s correlation), Hb and hematocrit (Pearson’s correlation), fracture type and surgery type (Cramér’s V), previous admission and referring hospital (Phi), sex and tamsulosin use (Phi), and inhaler use at admission and discharge (Phi).

